# Evaluating Risk Prediction for Advanced Age-related Macular Degeneration: Validation and Implementation of an Online Risk Calculator

**DOI:** 10.64898/2026.12.21.26370879

**Authors:** Johanna M. Seddon, Dikha De, Bernard Rosner

**Author notes:** Correspondence: Johanna M. Seddon, University of Massachusetts Chan Medical School, 55 Lake Avenue North, S3-119, Worcester, MA 01655.

## Abstract

**Purpose:** To validate a model to predict progression to advanced age-related macular degeneration (AMD) and implement the model in an online calculator.

**Design:** Prospective longitudinal study.

**Subjects:** In the derivation cohort, the Age-related Eye Disease Study (AREDS), among 2738 subjects (5027 eyes), 937 eyes progressed to advanced AMD (AAMD) (19%). In the external validation cohort, the Seddon Longitudinal Cohort Study (SLCS), among 3228 subjects (5908 eyes), 1246 eyes progressed to AAMD (21%).

**Methods:** The risk prediction model included baseline demographic factors, lifestyle behaviors, ocular variables (baseline AMD severity, fellow eye status), family history of AMD, and genetic factors related to progression. The clinical age-related maculopathy staging system (CARMS) was used to assess AMD status as 1-no AMD; 2-early; 3-intermediate; and advanced stages (4-geographic atrophy and 5-neovascular disease). A risk score was developed using the beta estimates derived from AREDS and was validated using SLCS data. The area-under-the-curve (AUC) and the number of progressors expected compared to observed (E/O) ratio were used to assess discrimination and calibration, respectively. In a novel analysis, we assessed the role of baseline AMD status as a mediator of the effect of the risk score on progression to advanced AMD. An online web-based calculator implementing the risk prediction tool was developed.

**Main Outcome Measures:** Progression to AAMD over 5 and 12 years follow-up.

**Results:** The risk prediction model had an AUC of 0.86 and 0.87 at 5 years follow-up for the derivation and validation cohort, respectively. For both cohorts, the 12 year AUC was 0.90. The E/O ratio in SLCS was 0.84 (95% CI 0.78–0.90), supporting acceptable overall calibration. The proportion of the total effect of the risk score mediated by baseline AMD status was 42% in the derivation cohort and 51% in the validation cohort. An online calculator providing the 5 year risk of progression in individual eyes is publicly available.

**Conclusion:** The AAMD risk prediction model derived from AREDS was externally validated in SLCS and can be implemented in a publicly available online calculator. The model can be used to identify individuals with higher risk of progression to advanced AMD and selection of participants for clinical trials.

## INTRODUCTION

Age-related macular degeneration (AMD) remains the leading cause of irreversible vision loss among older adults in developed countries, affecting approximately 196 million people worldwide with projections reaching 288 million by 2040.^1,2^ The progression to advanced AMD (AAMD)—whether geographic atrophy (GA) or neovascular (NV) AMD—carries profound consequences for patients’ quality of life and imposes substantial economic burden on patients and healthcare systems.^2,3^ As the global population ages, developing effective strategies to identify and manage high-risk individuals before irreversible vision loss occurs is an increasingly critical area of management of this disease. Risk prediction models serve as essential clinical tools to stratify patients according to risk categories, enable personalized monitoring, inform interventions and allocate resources efficiently.^4^

Risk prediction models for AMD began by including the few genetic variants known in 2006 ^5^ and evolved to include demographic, lifestyle, ocular and more newly discovered genetic variants. ^4,6–15^ Some models incorporate too few genetic factors and others include numerous variants lacking established associations with AMD progression. ^8,9,11,14^ A fundamental methodological limitation is the use of subjects rather than eyes as the unit of analysis, which fails to account for the independent predictive value of fellow eye status and neglects correlation between eyes. Additionally, some models do not account for the timing of progression events or do not account for correlated bilateral eye data when estimating discrimination and calibration—statistical considerations critical for accurate risk assessment.

We previously developed a risk prediction model for progression to AAMD using data from the Age-Related Eye Disease Study (AREDS) by incorporating eye-level analysis, baseline AMD status, AMD severity of the fellow eye, and family history as independent predictors. ^15^ It is essential to validate a model on an external population of comparable size and similar quality to the original derivation population to assess whether the model could be applied more generally to a wider population.

The current study has three primary objectives:

1. To <u>validate</u> the risk prediction model for progression to AAMD in the Seddon Longitudinal Cohort Study (SLCS), an independent cohort of comparable size and similar covariate data as AREDS, ^12^ by assessing: (A) <u>Discrimination</u> which is the model’s ability to distinguish high-risk progressing eyes from low-risk non-progressing eyes and is estimated by the area-under-the-curve (AUC), and (B) <u>Calibration</u> which is the ability of the model to provide accurate absolute risk estimates in an external population.
2. To perform a <u>mediation analysis</u> by evaluating the proportion of the total effect of the risk score on progression to advanced AMD explained or mediated by the baseline AMD status, which to our knowledge has not been reported previously.
3. To implement a prediction model as a self-administered <u>online risk calculator</u> to enhance clinical accessibility and facilitate its application in routine practice.

## METHODS

### Derivation dataset

Details of the Age-Related Eye Disease Study (AREDS) have been previously reported. ^16^ This study began in 1992 and was designed to evaluate the effect of antioxidants and mineral supplements on AMD and cataract risk in a clinical trial, and to evaluate risk factors for progression to advanced stages of AMD in an observational study. Deidentified data was accessed from NIH Database of Genotype and Phenotypes through accession number phs000001.v3.p1. This study was registered at clinicaltrials.gov as NCT00594672. Participants were aged 55 to 80 years at baseline.

We previously developed a risk model including non-genetic and genetic predictors including age group, race, BMI, smoking status, daily multivitamin intake, AREDS supplement use, baseline AMD severity group, baseline AMD status of the fellow eye, family history of AMD and 12 genetic variants associated with progression to AAMD [Complement factor H (*CFH*) Y402H (rs1061170); age-related maculopathy susceptibility 2/high-temperature requirement A serine peptidase 1 (*ARMS2/HTRA1*) A69S (rs10490924); *CFH* (rs1410996); *CFH* R1210C (rs121913059); complement component 3 (*C3*) R102G (rs2230199); *C3* K155Q (rs147859257); RAD51 paralog B (*RAD51B*; rs8017304); transforming growth factor β receptor type 1 (*TGFBR1*; rs334353); ATP-binding cassette transporter (*ABCA1*; rs1883025); heat shock protein family H (Hsp110) member 1/β3-glucosyltransferase (*HSPH1/B3GALTL*; rs9542236); TIMP metallopeptidase inhibitor 3 (*TIMP3*; rs9621532); and solute carrier family 16 member 8 (*SLC16A8*; rs8135665). ^15^

To broaden the clinical applicability of the model, and to facilitate comparison between the 2 cohorts in this study, we used the Clinical Age-Related Maculopathy Staging (CARMS) grading scale which does not require detailed assessment of fundus photographs at a Reading Center as used for the AREDS severity scale (see details below). ^17^ The major predictors were available for both the derivation and validation datasets. Variables unique to the AREDS cohort (use of AREDS supplements and multivitamin use) were excluded to enhance comparability of the 2 cohorts. We refit our predictive model in the derivation (i.e. AREDS) dataset using the CARMS AMD grading scale and computed a risk score using the beta estimates from this updated model.

### Validation dataset

The Seddon Longitudinal Cohort Study (SLCS) is a large independent AMD study that began in 1985 (J.M.S., Principal Investigator) to determine risk and protective factors for prevalence and progression from early, intermediate to advanced stages of AMD. The cohort has been leveraged for several epidemiologic and genetic studies of AMD and includes a biorepository of biologic samples. ^3,5,7,12,18–29^ Participants were derived from clinic populations, as well as patient and nationwide referrals. For this analysis, the age at baseline ophthalmic examination was restricted to ≥ 50 years and follow-up time was truncated to 12 years, to match the enrollment age and the follow-up time of the AREDS cohort.

The research adhered to the tenets of the Declaration of Helsinki and was performed under approved institutional review board protocols (at all AREDS centers and UMass Chan Medical School). Informed consent was obtained.

### Variable definitions and measurements

Demographic variables, including age, sex, and race/ethnicity, were self-reported at baseline using standardized questionnaires for both cohorts. Age was categorized into groups of 50-64, 65-74, or ≥75 years. Race was reported as ‘White—not of Hispanic origin’, ‘Black—not of Hispanic origin’, ‘Hispanic’, ‘Asian’ or ‘Pacific Islander’, and ‘other’ and grouped for analysis as ‘non-Hispanic White’ or ‘other’. Lifestyle factors, including BMI and smoking status, were also assessed at baseline using standardized questionnaires; BMI was calculated using self-reported height and weight, and smoking status was categorized as ‘Never’: those who never smoked cigarettes; ‘Past’: those who ever reported smoking 6 months or longer and were not smoking at baseline; and ‘Current’: those who reported smoking at baseline. Family history of AMD was evaluated according to the number of first- and second-degree relatives with AMD characterized as No (for none or unsure), or Yes (≥ 1 family members affected).

#### CARMS Grading System

Eyes were classified by using the Clinical Age-Related Maculopathy Staging (CARMS) system ^17,30^ to enhance comparability between the two datasets. Clinical data at each visit was used to categorize both eyes of each subject according to the CARMS system. The AREDS system used the Wisconsin grading classification based on review of color fundus photography and combined intermediate AMD with noncentral GA into one grade (grade 3) and combined central atrophy and neovascular disease along with visual loss likely due to AMD into another grade (grade 4). When conducting genetic analyses, the classification of specific sub-phenotypes can be informative. We therefore used the CARMS system to reclassify subjects into a separate GA category (central or noncentral, because there is no evidence that these 2 types are different in their etiology), and defined NV as a separate category.

According to CARMS: eyes were assigned to stage 5 if there were any definitive signs of NV such as hemorrhagic retinal detachment, hemorrhage under the retina or retinal pigment epithelium, or subretinal fibrosis. Eyes classified as stage 4 had GA either in the center grid or anywhere within the grid and without any record of hemorrhage. Grades 4 and 5 are stages of AAMD. Eyes with large drusen (≥125 μm) were assigned to stage 3 and eyes with intermediate drusen (63–124 μm) were assigned to stage 2, if there were no signs of AAMD. Eyes with either no drusen or only a few small drusen (<63 μm) were assigned to stage 1 and were considered as no AMD. Eyes in the SLCS were classified based on ocular records and multimodal ocular imaging (including fundus photography, optical coherence tomography (OCT), , autofluorescence and infrared imaging). Cross-classification between the AREDS 12-step severity scales and CARMS demonstrated a high Spearman-rank correlation coefficient (*ρ* = 0.90) (**Supplemental Table 1**). In addition, when the AREDS severity scale was converted into 5 severity groups using the same clinical criteria as CARMS, the Kappa coefficient was high (*κ* = 0.85).

### Genetic variables

The DNA samples for the AREDS study population were purchased from the AREDS repository. Blood or salivary samples for the validation cohort were obtained from enrolled study participants processed for DNA according to a standard study protocol. Genotypes were determined using array-based genotyping and gene sequencing platforms as previously described. ^5,20,31–33^ All single nucleotide polymorphisms (SNPs) had a high genotype call rate (> 98%), none deviated from Hardy-Weinberg equilibrium (P < 10^-3^), and none failed a differential missing test between groups being compared. PLINK was used to perform all quality control steps.^34,35^

### Main outcome measure

The endpoint was progression to advanced AMD, either grade 4 (GA) or grade 5 (NV). In AREDS, progression for each eye was defined as transition from no AMD, early or intermediate AMD to AAMD confirmed over 2 consecutive visits ≥ 6 months apart as previously described. ^15^ In SLCS, time of progression was defined as time of the first visit when either GA or NV were documented, using the clinical examination, available records and ocular images.

Participants with advanced disease in both eyes at baseline were excluded from analysis since they did not have an eye eligible to progress. Time since baseline was used as the time scale for the AREDS analysis. In SLCS, follow-up time for a progressing eye was defined as the midpoint between the clinic visit date when an eye progressed (t_n_) and the date of the preceding visit (t_n-1_). An eye was censored at the earliest date (or time) of the following: confirmed diagnosis of AAMD, at 5- or 12-years follow-up, loss to follow up, or death. Based on these definitions, fellow eyes may have the same or different event or censoring time, which improves the precision of the analysis.

### Risk score development

We derived the beta coefficients from the derivation cohort using survival analysis methodology with the eye as the unit of analysis, including the baseline CARMS grade and other covariates (age group, race, sex, education, BMI, smoking, fellow eye status and a genetic risk score based on the 12 variants described above) to create a Risk Score.

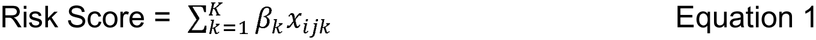

where *β_k_* is the regression coefficient for the *k*^th^ variable and *x_ijk_* is the value of the *k^t^*^h^ variable for the *j^t^*^h^ eye of the *i*^th^ subject. The beta estimates for all variables in the risk score are shown in **Supplemental Appendix.**

### Risk stratification: Positive and negative predictive value

The risk score was ranked using quartiles in both cohorts. An eye was considered test positive if it was in quartile 4, as test intermediate if in quartile 3 and test negative if in quartiles 1 and 2. Positive predictive value (PPV) was calculated as the proportion of eyes that progressed among eyes that were test positive. Negative predictive value (NPV) was calculated as the proportion of eyes that did not progress among eyes that were test negative.

Cumulative incidence was estimated over 12 years by using the Kaplan-Meier plots and adjusting for competing mortality risk as described previously, ^10,12^ across risk score quartiles in both cohorts.

### Statistical Analysis

Progression was evaluated using survival analysis methodology with the eye as the unit of analysis (using PROC PHREG with the aggregate option in SAS 9.4, allowing for the use of correlated data in eye-specific analyses). Associations between risk factors and progression to AAMD were assessed using Cox proportional hazards models. Hazard ratios (HRs) were estimated, and 95% confidence intervals (CI) were calculated. All statistical analyses were performed using SAS version 9.4.

The risk score was validated in SLCS by assessing discrimination and calibration, which were defined as follows:

A) Model <u>discrimination</u> was computed using the AUC (C-statistic) to assess progression to AAMD over 5-year and 12-year time points. The AUC estimates the probability that a random progressing eye has a higher risk score than a random non-progressing eye over a specific follow-up time. For AUC calculations, an eye was included if it either progressed within 5 years or did not progress and was followed for at least 5 years i.e. there was a non-progressing follow-up visit at time ≥ 5 years. A similar strategy was used to calculate AUC over 12 years.

B) <u>Calibration</u> in the validation cohort was assessed by computing the expected number of eyes that progressed (E) according to a risk model based on the derivation cohort divided by the observed number of eyes that progressed (O) across the deciles of the risk score over a given time period. This predicted versus observed risk (E/O ratio) was calculated using a modified version of the Hosmer-Lemeshow test, accounting for time-to-event data. ^12,36^

### Mediation analysis

#### Rationale: Influence of risk factors on baseline AMD severity

We define progression as advanced AMD occurring after the baseline non-advanced stage of AMD. However, some risk factors evaluated as predictors of future progression have already had an influence on the development of the baseline grade. The most obvious example of this is the genetic risk score, which is determined at birth, does not change over time, and may have a lifelong influence on progression through stages of AMD over time.

A standard AAMD proportional hazards (PH) models is given in Equation 2.

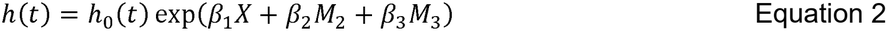

where X = risk score without including the beta estimates for baseline AMD severity,

*M*_2_ = 1 if an eye is in AMD severity stage 2 (i.e., early AMD) at baseline, = 0 otherwise,

*M*_3_ = 1 if an eye is in AMD severity stage 3 (i.e., intermediate AMD) at baseline, = 0 otherwise.

Note that *β*_1_ (i.e. regression coefficient or the log-hazard ratio for X) is obtained from a PH model that also includes *M*_2_ and *M*_3_. In this model, baseline AMD severity is used as a covariate. The risk score mentioned in Equation 1 can also be expressed as:

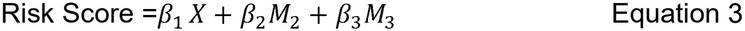

In Equation 2, we assess the <u>direct effect (D)</u> of the risk score which is the effect of X conditional on baseline AMD stage. This is the effect of the risk score on incident AAMD <u>among eyes with the same baseline AMD stage.</u>

However, there is also an indirect effect (I) which is the effect of the risk score on time to incident AAMD (T) that is explained by the association of the risk score (X) in Equation 3 with the baseline AMD stage (M). Components of the risk score were in existence before baseline AMD status was ascertained/manifested e.g. genetics, older age, and/or environmental risk factors, which influenced its longitudinal development.

Therefore, we consider baseline AMD stage as a possible mediator (M) of the association between baseline risk factors (X) and time to AAMD progression (T) as depicted in **Figure 1**. In Figure 1, *a* is the association between the risk factors on baseline AMD and *b* is the association between baseline AMD stage and time to AAMD progression. The product *a* × *b* is the indirect effect of the risk factors and time to AAMD progression. The direct effect of the risk factors on the outcome is represented as *d*. Therefore, the total effect of the risk factors on progression to AAMD is represented as (*a* × *b*) + *d*. The proportion of the risk score mediated by baseline AMD status is the proportion of the total effect, accounted for by the mediators 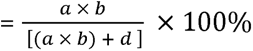. See **Supplemental Appendix** for further details.

**Figure 1:**
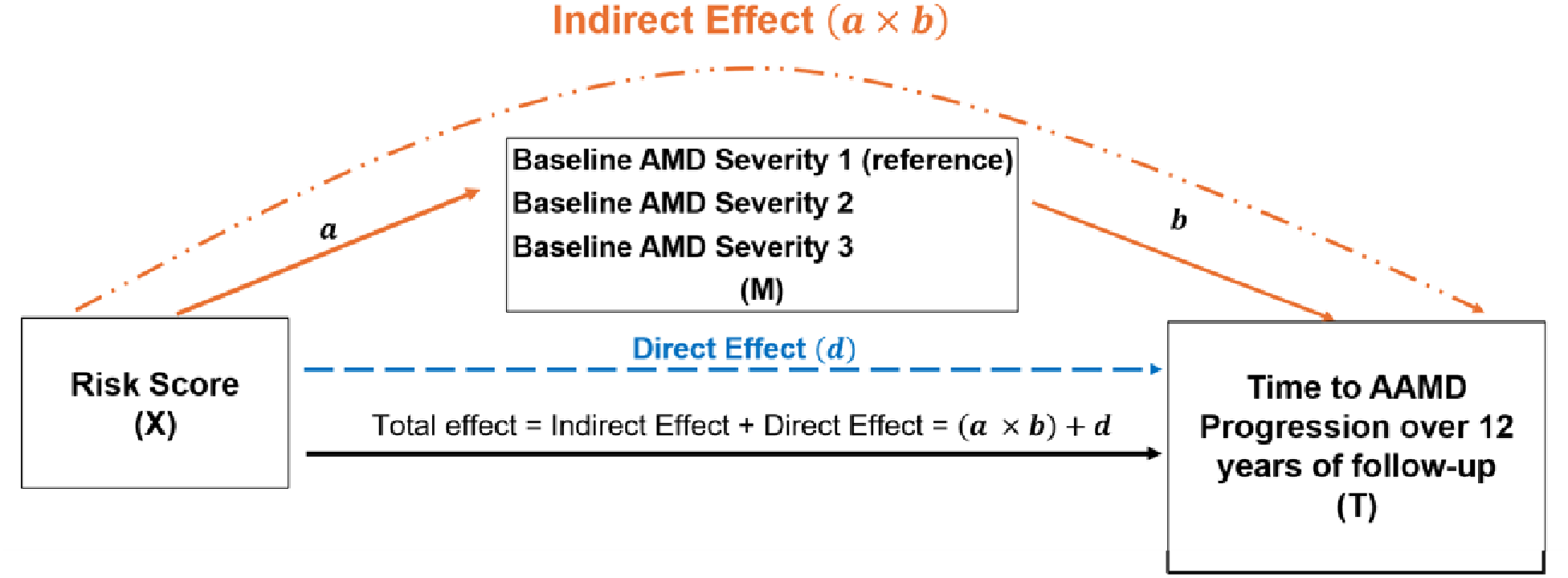
Baseline AMD severity as a mediator (M) of the association between AMD risk factors (X) and time to AAMD progression (T), where *a* is the association of risk factors (X) with baseline AMD severity (M) and *b* is the association between baseline AMD severity (M) with time to AAMD progression over 12 years of follow-up (T). The product *a* x *b* is the indirect effect of the risk factors on progression to AAMD. The direct effect of the risk factors on the outcome is represented as *d*. Therefore, the total effect of the risk factors on progression to AAMD is represented as (*a* × *b*) + *d*. AMD = age-related macular degeneration; AAMD = advanced AMD.

### Online risk calculator development

To facilitate clinical use, the AAMD risk prediction model was implemented as a publicly accessible online web-based calculator integrated into the Your Disease Risk® platform to deliver personalized risk estimates to users with known or suspected AMD.^37^ Your Disease Risk® is a free educational tool that was developed for Siteman Cancer Center at Barnes-Jewish Hospital and Washington University School of Medicine by a diverse group of researchers, clinicians, programmers and health communication experts to create an estimate of risk for various chronic diseases. ^38^ The tool is a responsive web application that runs in any modern web browser on desktop, tablet, or smartphone.

The calculator architecture combined three core components: (1) demographics and lifestyle (age, sex, race/ethnicity, smoking status, body mass index, family history of AMD use of daily multivitamin or AREDS-type eye supplementation); (2) clinical inputs (baseline AMD severity for each non-advanced eye) and (3) genetic data from user-provided genotyping results or direct-to-consumer genetic testing reports. When individual-level genetic variant data were missing, regression coefficients were assigned based on population-level allele frequency estimates derived from Genome Aggregation Database (gnomAD™) ^39^ or 1000 Genomes Project Consortium ^40^ to estimate expected genotype probabilities, allowing risk calculation to proceed without requiring complete genetic information. Risk estimates for individuals with missing genetic data may be less precise than those for individuals with complete genetic information.

The calculator output is a personalized 5 year risk estimate for each non-advanced eye, adjusted for competing mortality risk. Risk estimates are categorized into five groups (very low: < 1%; low: ≥ 1 to < 10%; moderate: ≥ 10 to < 30%; high: ≥ 30 to < 50%; very high: ≥ 50%) as described previously.^12,15^ For ease of clinical use, the risks are displayed against a three-band traffic light color-coded bar [green for the low range (<10%), yellow for the medium range (≥10 to <30%), red (≥30%) for the high range], alongside general AMD prevention guidance. All user data, including genetic and demographic information, are processed in real-time with no permanent storage beyond the calculation period.

## RESULTS

### Baseline characteristics

Baseline characteristics of eyes and progression status over 12 years in the derivation (AREDS) and validation (SLCS) cohorts are summarized in **Table 1**. The AREDS derivation cohort included 5027 eyes (from 2738 subjects) of which 937 (19%) progressed to AAMD. The SLCS validation cohort included 5908 eyes (from 3228 subjects) and 1246 (21%) progressed to AAMD.

**Table 1.** Baseline Charateristics of Eyes by Progression to Advanced Age-Related Macular Degeneration in Derivation and Validation cohorts over 12 years of Follow-up.

| **Variables** | **Derivation Cohort (AREDS)** |  |  |  | **Validation Cohort (SLCS)** |  |  |  |
|  | **Total eyes (N,%)** | **Non-progressing eyes (N,%)** | **Eyes progressing to AAMD (N,%)** | **HR (95% CI)<sup>a</sup>;** | **Total eyes N (%)** | **Non-progressing eyes N (%)** | **Eyes progressing to AAMD N (%)** | **HR (95% CI)<sup>a</sup>;** |
|  | **N = 5027 (100)** | **N = 4090 (81)** | **N = 937 (19)** | **P-Value** | **N= 5908 (100)** | **N = 4662 (79)** | **N = 1246 (21)** | **P-Value** |
|---|---|---|---|---|---|---|---|---|
| **Age** |  |  |  |  |  |  |  |  |
| 50 - 64 years | 953 (19) | 833 (20) | 120 (13) | *1.00 (Ref)* | 1673 (28) | 1461 (31) | 212 (17) | *1.00 (Ref)* |
| 65 - 74 years | 3289 (65) | 2708 (66) | 581 (62) | 1.5 (1.2 - 1.9); 0.007 | 2779 (47) | 2215 (48) | 564 (45) | 1.7 (1.4 - 2.1); <0.001 |
| ≥75 years | 785 (16) | 549 (14) | 236 (25) | 3.1 (2.4 - 4.0); <0.001 | 1456 (25) | 986 (21) | 470 (38) | 4.0 (3.3 - 5.0); <0.001 |
| **Race** |  |  |  |  |  |  |  |  |
| Non-white | 181 (4) | 173 (4) | 8 (1) | *1.00 (Ref)* | 99 (2) | 91 (2) | 8 (1) | *1.00 (Ref)* |
| White | 4846 (96) | 3917 (96) | 929 (99) | 4.4 (2.3 - 8.8); <0.001 | 5809 (98) | 4571 (98) | 1238 (99) | 2.4 (1.0 - 6.1); 0.06 |
| **Sex** |  |  |  |  |  |  |  |  |
| Male | 2204 (44) | 1800 (44) | 404 (43) | *1.00 (Ref)* | 2700 (46) | 2203 (47) | 497 (40) | *1.00 (Ref)* |
| Female | 2823 (56) | 2290 (56) | 533 (57) | 1.1 (0.9 - 1.3); 0.22 | 3208 (54) | 2459 (53) | 749 (60) | 1.6 (1.4 - 1.8); <0.001 |
| **Education** |  |  |  |  |  |  |  |  |
| ≥ high school | 3389 (67) | 2824 (69) | 565 (60) | *1.00 (Ref)* | 3991 (68) | 3231 (69) | 760 (61) | *1.00 (Ref)* |
| <high school | 1638 (33) | 1266 (31) | 372 (40) | 1.4 (1.2 - 1.6); <0.001 | 1917 (32) | 1431 (31) | 486 (39) | 1.3 (1.1 - 1.5); <0.001 |
| **Body Mass Index** |  |  |  |  |  |  |  |  |
| < 25 | 1687 (33) | 1405 (34) | 282 (30) | *1.00 (Ref)* | 2143 (36) | 1715 (37) | 428 (34) | *1.00 (Ref)* |
| 25 - 29 | 2131 (43) | 1739 (42) | 392 (42) | 1.2 (1.0 - 1.4); 0.13 | 2456 (42) | 1906 (41) | 550 (44) | 1.1 (1.0 - 1.3); 0.14 |
| ≥30 | 1209 (24) | 946 (23) | 263 (28) | 1.4 (1.2 - 1.8); 0.005 | 1309 (22) | 1041 (22) | 268 (21) | 1.2 (1.0 - 1.5); 0.09 |
| **Smoking** |  |  |  |  |  |  |  |  |
| Never Smoker | 2398 (48) | 2032 (50) | 366 (39) | *1.00 (Ref)* | 2569 (43) | 2085 (45) | 484 (39) | *1.00 (Ref)* |
| Past smoker | 2350 (47) | 1860 (46) | 490 (52) | 1.5 (1.3 - 1.7); <0.001 | 3001 (51) | 2319 (50) | 682 (55) | 1.3 (1.2 - 1.5); <0.001 |
| Current smoker | 279 (5) | 198 (5) | 81 (9) | 2.6 (1.9 - 3.5); <0.001 | 338 (6) | 258 (5) | 80 (6) | 1.8 (1.3 - 2.4); <0.001 |

AAMD = advanced age-related macular degeneration; AREDS = Age-related Eye Disease Study; CI = Confidence Interval; HR = Hazard Ratio; SLCS = Seddon Longitudinal Cohort Study
<sup>a</sup> Model adjusted for all variables in the table<sup>.</sup>
<sup>b</sup> Referent age group was 55-64 in AREDS, 50-64 in SLCS.

Both cohorts were similar across demographic and lifestyle variables. Older age at baseline was associated with progression: in the derivation cohort those aged 65-74 had a HR = 1.5 and those ≥ 75 years had HR = 3.1 (P<0.001), compared with those aged 55-64 years. In the validation cohort there was a similar pattern with slightly steeper age-related increase in progression to AAMD [65–74 years: HR = 1.7; ≥ 75 years: HR = 4.0, P<0.001]. Race was associated with progression in the derivation cohort: white participants had higher rate of progression compared with non-white participants (HR = 4.4, 95% CI 2.3-8.8). In the validation cohort, a trend in the same direction was observed (HR = 2.4, 95% CI 1.0-6.1). Sex was not significantly associated with progression to AAMD in the derivation cohort, whereas females had a higher rate of progression in the validation cohort (HR = 1.6, 95% CI 1.4-1.8). Lower educational attainment (< high school) was associated with increased risk of progression in both cohorts [HR (derivation cohort) = 1.4, 95% CI 1.2–1.6; HR (validation cohort) = 1.3, 95% CI 1.1-1.5].

Body mass index (BMI) showed a modest relationship with progression. In the derivation cohort, BMI ≥30 was associated with higher risk of progression (HR = 1.4, 95% CI 1.2-1.8). In the validation cohort, the association was in the same direction of effect but weaker (HR = 1.2, 95% CI 1.0–1.5). Past and current smoking was associated with increased risk of progression in both cohorts. Among past smokers in the derivation cohort, HR = 1.5, 95% CI 1.3-1.7 and in the validation cohort HR = 1.3, 95% CI 1.2-1.5, compared to never smokers. Current smoking was associated with higher rates of progression in both cohorts, HR (derivation) = 2.6, 95% CI 1.9-3.5 and HR (validation) = 1.8, 95% CI 1.3-2.4, as compared to never smokers.

Baseline ocular characteristics of both cohorts are provided in **Supplemental Table 2**. Having a fellow eye that was advanced at baseline was associated with a higher risk of progression of the non-advanced eye, compared to having a fellow eye that was non-advanced at baseline (derivation cohort: HR = 2.5; 95% CI, 2.1–2.9; validation cohort: HR = 2.2; 95% CI, 1.8–2.6). Higher baseline AMD severity status was strongly associated with AAMD progression in both cohorts (P<0.001).

### Probability of progression

Kaplan-Meier curves in **Figure 2** demonstrate the cumulative probability of progression to advanced AMD over the 12-year follow-up period in both cohorts. In the derivation cohort the cumulative probability of progression rose to approximately 23% at 12 years of follow-up. In the validation cohort, the cumulative incidence of progression was slightly higher, rising to approximately 27% at 12 years of follow-up.

**Figure 2.**
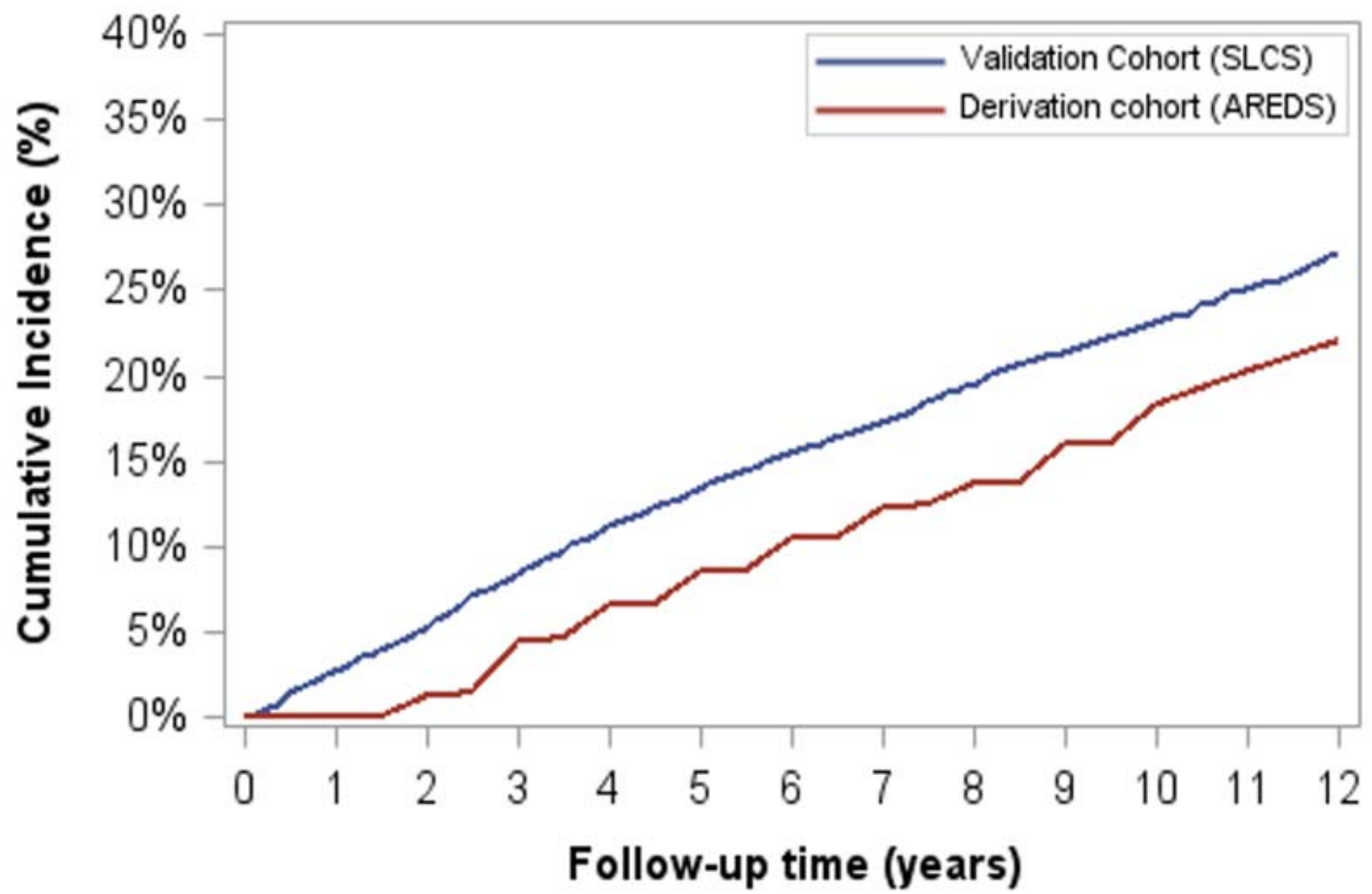
Cumulative incidence of advanced age-related macular degeneration over 12 years of follow-up in the derivation and validation cohorts. AREDS= Age-related eye disease study; SLCS= Seddon longitudinal cohort study

### Risk score

The risk score for progression was calculated from the derivation cohort and then tested in the validation cohort, as described above. In both cohorts, the distribution of the risk score differed substantially between eyes that progressed to AAMD and those that remained non-advanced, with excellent separation in both cohorts (**Figure 3**). In the derivation cohort, eyes that progressed to advanced AMD over 5 and 12 years had generally higher scores compared to non-progressing eyes. The validation cohort demonstrated a similar pattern of separation between progressing and non-progressing eyes according to the risk score.

**Figure 3.**
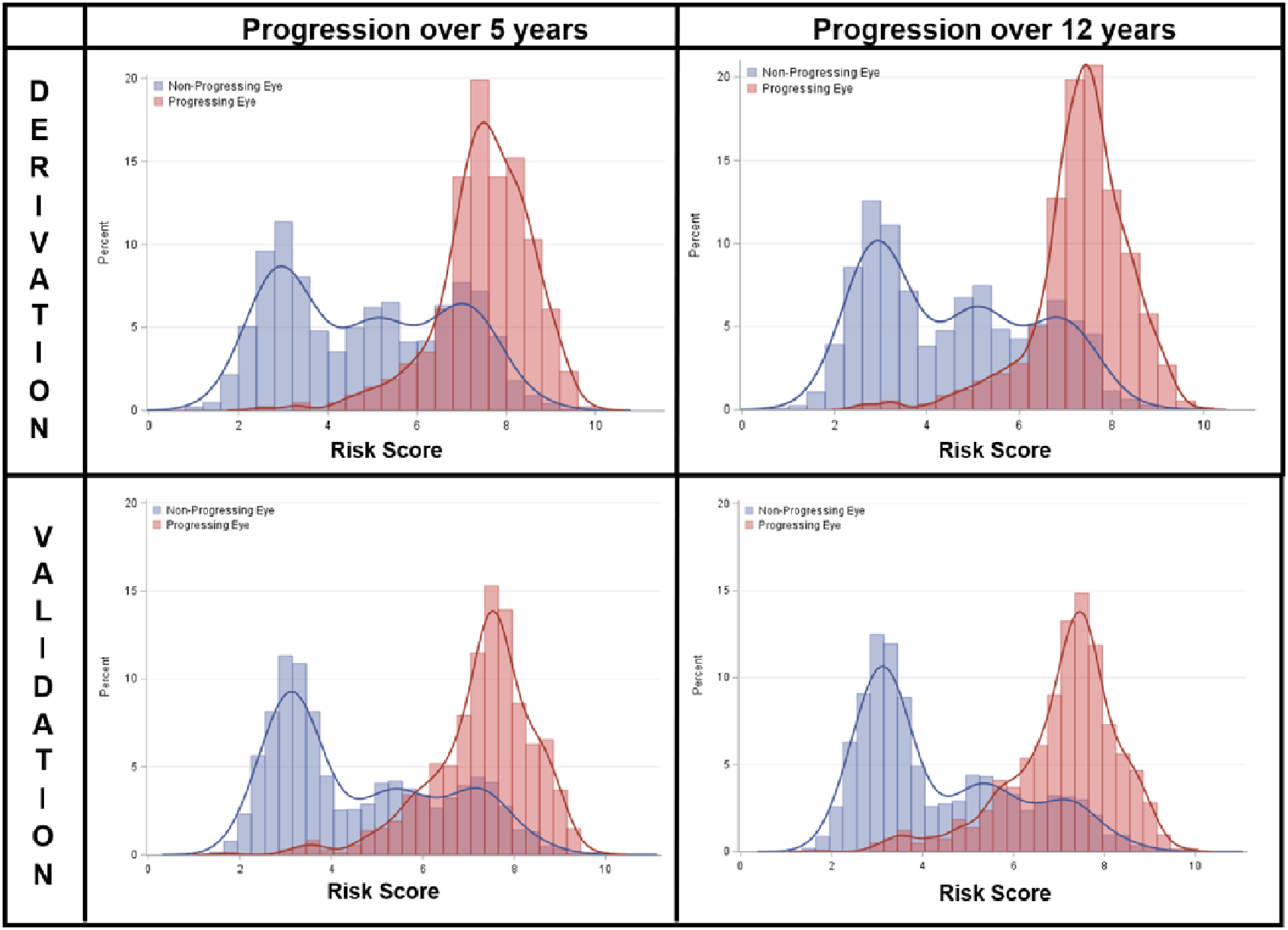
Distribution of risk scores by progression to advanced age-related macular degeneration at 5 and 12 years in the derivation and validation cohorts, shown with kernel density curves overlaid. Percent equals percentage of eyes with a specific risk score among progressing eyes (red curves) and non-progressing eyes (blue curves).

The overlapping kernel density curves in Figure 3 (shown as lines overlaid on the histograms) illustrate the probability density at each risk score value. In both cohorts, the distribution of risk scores for progressing eyes has less variation (higher peak) and is shifted to the right relative to the distribution of risk scores for non-progressing eyes. Although there is overlap between the curves for the non-progressing and progressing eyes, the separation between the two density curves is consistent for both 5 and 12 years of follow-up.

### Discrimination

As shown in **Table 2**, the risk score demonstrated excellent discrimination for progression to advanced AMD in the derivation cohort: AUC (5-year) = 0.86 (95% CI 0.85–0.88) and AUC (12-year) = 0.90 (95% CI 0.89–0.92). In the validation cohort, the risk score demonstrated comparable discrimination: AUC (5-year) = 0.87 (95% CI 0.85–0.88) and AUC (12-year) = 0.90 (95% CI 0.89–0.92). These nearly identical AUCs between derivation and validation cohorts indicate that the AREDS-derived model generalizes well to an independent population. Baseline AMD severity was the strongest single predictor of progression to advanced AMD in both cohorts. The AUC with the risk score was significantly higher as compared to a model with only the baseline AMD severity (P<0.001), as also seen in previous reports. ^15^ This justifies the incorporation of predictors other than baseline AMD into the prediction model.

**Table 2.** Area under the receiving operating characteristic curve (AUC) for Derivation and Validation Cohort for Progression to Advanced Age-related Macular Degeneration over 5 and 12 years of Follow-up.

| **Follow-up Time** | **Model** | **Total Eyes** | **Eyes progressing to AAMD** | **Non-progressing eyes<sup>a</sup>** | **AUC (95% CI)** | **P-value<sup>d</sup>** | **P_het<sup>e</sup>** |
|---|---|---|---|---|---|---|---|
| **Derivation Cohort (AREDS)** |  |  |  |  |  |  |  |
| 5 years | Baseline Severity Only<sup>b</sup> | 5008 | 427 | 4581 | 0.80 (0.77 - 0.82) | 0.011 | <0.001 |
|  | Risk Score Model<sup>c</sup> |  |  |  | 0.86 (0.85 - 0.88) | <0.001 |  |
| 12 years | Baseline Severity Only<sup>b</sup> | 1731 | 937 | 794 | 0.84 (0.82 - 0.85) | 0.007 | <0.001 |
|  | Risk Score Model<sup>c</sup> |  |  |  | 0.90 (0.89 - 0.92) | <0.001 |  |
| **Validation Cohort (SLCS)** |  |  |  |  |  |  |  |
| 5 years | Baseline Severity Only<sup>b</sup> | 4979 | 732 | 4247 | 0.82 (0.80 - 0.84) | 0.008 | <0.001 |
|  | Risk Score Model<sup>c</sup> |  |  |  | 0.87 (0.85 - 0.88) | <0.001 |  |
| 12 years | Baseline Severity Only<sup>b</sup> | 3081 | 1246 | 1835 | 0.86 (0.85 - 0.88) | 0.007 | <0.001 |
|  | Risk Score Model<sup>c</sup> |  |  |  | 0.90 (0.89 - 0.92) | <0.001 |  |

AMD = age-related macular degeneration; AAMD = advanced AMD; AUC = Area under receiving operating curve; AREDS= Age-related eye disease study; SLCS= Seddon longitudinal cohort study; SE = standard error
<sup>a</sup> For AUC calculations, an eye was not included if the eye was a non-progressor and was not followed for 5 or 12 years.
<sup>b</sup> Model with baseline AMD severity groups only.
<sup>c</sup> Model with risk score derived from derivation cohort and includes age group, sex, education, race, body mass index, smoking status, baseline AMD severity, baseline AMD status of fellow eye, family history of AMD, and genetic risk score.
<sup>d</sup> The p-value relates to a comparison of the AUC of the model to an AUC of 0.5 (no discrimination).
<sup>e</sup> P\_het is the P for heterogeneity which relates to a comparison of the model with baseline severity only to the risk score model.

### Calibration

The calibration plot for the 5-year follow-up in SLCS across risk score deciles is shown in **Figure 4**. In the first five deciles of the score, both expected/predicted and observed probabilities of progression are close to 0. The five upper deciles indicate that there is a slight overestimation of risk for deciles 6 through 9, and a slight underestimation of risk for decile 10. The overall E/O ratio across all 10 deciles was 0.84 (95% CI 0.78–0.90), indicating adequate calibration.

**Figure 4.**
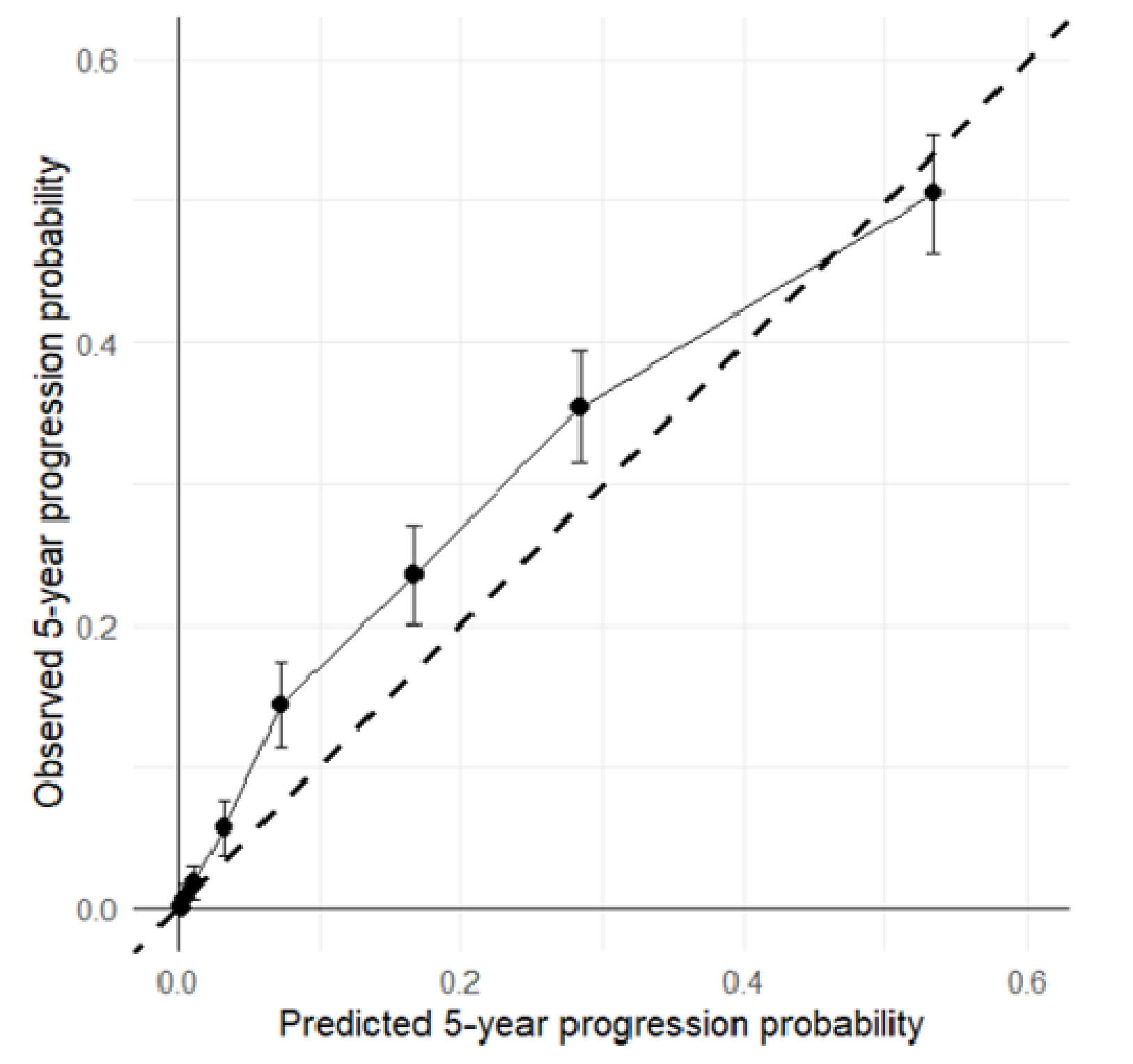
Calibration plot of observed vs predicted 5–year event probabilities in the validation cohort, across deciles of the risk score. Deciles are indicated with a black dot, and vertical bars represent 95% confidence intervals for the probabilities.

### Risk stratification, predictive accuracy and cumulative incidence

Risk stratification by risk score quartiles revealed excellent discrimination between progressing and non-progressing eyes (**Table 3**). In the derivation cohort, eyes in the lowest risk quartiles (Q1–Q2, mean risk score 3.3) had 0% progression rate over 5 years and 1% progression rate over 12 years. In contrast, eyes in the highest risk quartile (Q4, mean risk score 7.7) had a 28% progression rate over 5 years and 58% over 12 years. The intermediate risk quartile Q3 (mean risk score 6.1) showed intermediate progression: 6% over 5 years and 16% over 12 years.

**Table 3.** Risk Stratification by Risk Score: Progression Rates and Positive and Negative Predictive Values over 5 and 12 years of follow-up

| **Distribution by quartiles** | **Risk Score<sup>a</sup>** | **N (eyes)** | **5 year follow-up** |  |  |  | **12 year follow-up** |  |  |  |
|  |  |  | **Eyes progressing to AAMD over 5 years** | **Percent Progression** | **Positive Predictive Value** | **Negative Predictive Value** | **Eyes progressing to AAMD over 12 years** | **Percent Progression** | **Positive Predictive Value** | **Negative Predictive Value** |
|---|---|---|---|---|---|---|---|---|---|---|
| **Derivation cohort (AREDS)** |  |  |  |  |  |  |  |  |  |  |
| Quartiles 1 - 2 (Test Negative) | 3.3 (0.9), 0.7 -5.0 | 2510 | 12 | 0% | - | **100%** | 33 | 1% | - | **99%** |
| Quartile 3 | 6.1 (0.6), 5,1 - 6.9 | 1303 | 77 | 6% | - | - | 204 | 16% | - | - |
| Quartile 4 (Test Positive) | 7.7 (0.6), 7.0 - 9.9 | 1214 | 338 | 28% | **28%** | - | 700 | 58% | **58%** | - |
| **Validation cohort (SLCS)** |  |  |  |  |  |  |  |  |  |  |
| Quartiles 1 - 2 (Test Negative) | 3.2 (0.6), 1.4 - 4.6 | 2969 | 19 | 1% | - | **99%** | 57 | 2% | - | **98%** |
| Quartile 3 | 5.8 (0.6), 4.7 - 6.8 | 1482 | 177 | 12% | - | - | 339 | 23% | - | - |
| Quartile 4 (Test Positive) | 7.7 (0.6), 6.9 - 10.0 | 1457 | 536 | 37% | **37%** | - | 850 | 58% | **58%** | - |

AAMD = advanced age-related macular degeneration; AREDS= Age-related eye disease study; SLCS= Seddon longitudinal cohort study
<sup>a</sup> Mean (SD), Range for risk score derived from derivation cohort and includes age group, sex, education, race, body mass index, smoking status, baseline AMD severity, baseline AMD status of fellow eye, family history of AMD, and genetic risk score.

The validation cohort showed comparable or slightly higher progression rates at each risk level. Eyes in quartiles Q1–Q2 (mean risk score 3.2) had 1% progression over 5 years and 2% over 12 years, while quartile Q4 (mean risk score 7.7) had 37% 5-year progression and 58% 12-year progression. Quartile Q3 (mean risk score of 5.8) showed 12% 5-year and 23% 12-year progression.

Negative and positive predictive values provided clinically interpretable risk estimates. Using quartiles Q1–Q2 as the “test-negative” category, NPVs were >99% in both AREDS and SLCS over 5-years follow-up and remained very high over 12 years (99% in AREDS, 98% in SLCS). These values indicate that eyes in the lowest risk categories have an extremely low probability of progressing to advanced AMD within the specified timeframe. Using quartile Q4 as “test-positive,” PPVs were 28% in AREDS and 37% in SLCS over 5 years, and 58% in both cohorts over 12 years. These values indicate that approximately more than half of the eyes in the highest risk category will progress to advanced AMD over a 12-year period—a finding that emphasizes both the strong predictive value of high-risk status and the heterogeneity even within the highest-risk group.

Kaplan-Meier curves adjusted for competing mortality also demonstrated clear and sustained separation in cumulative incidence of AAMD across quartiles of the risk score in both the derivation and validation cohorts (**Figures 5 and 6**). In the derivation cohort, eyes in the highest risk-score quartile had substantially greater cumulative incidence of AAMD over the time of follow-up than eyes in quartiles 1–2 and quartile 3, with separation apparent early and widening over time. Incidence of AAMD over 12 years of follow-up was 1-3% in Q1-Q2, 17% in Q3 and 52% in Q4. A similar pattern was observed in the validation cohort, supporting the ability of the risk score to stratify risk of progression to AAMD in an independent cohort. Incidence of AAMD in the validation cohort over 12 years of follow-up was 1-2% in Q1-Q2, 18% in Q3 and 66% in Q4 .

**Figure 5.**
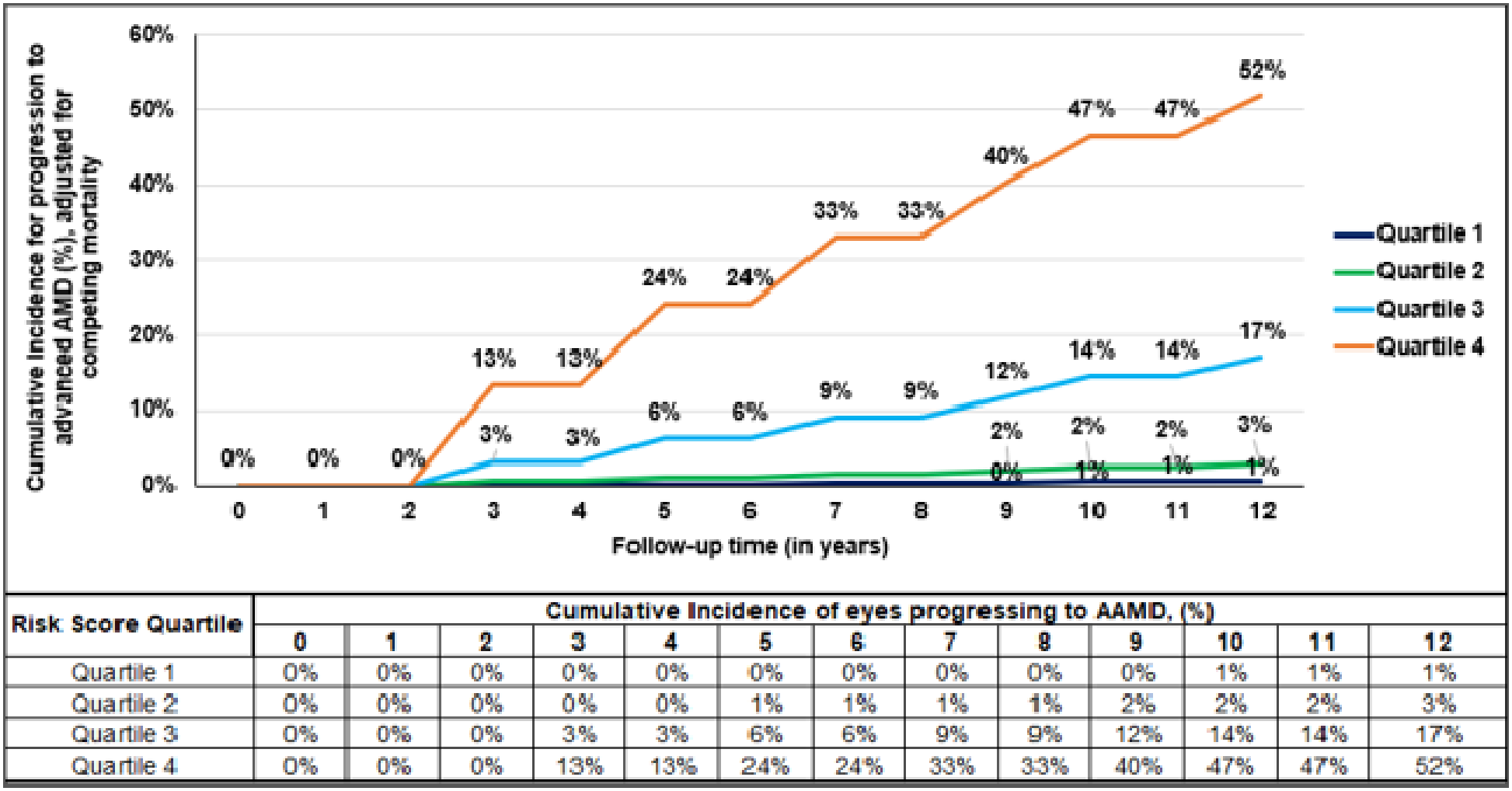
Kaplan-Meier curves by risk score quartiles, adjusted for competing mortality in the derivation cohort.

**Figure 6.**
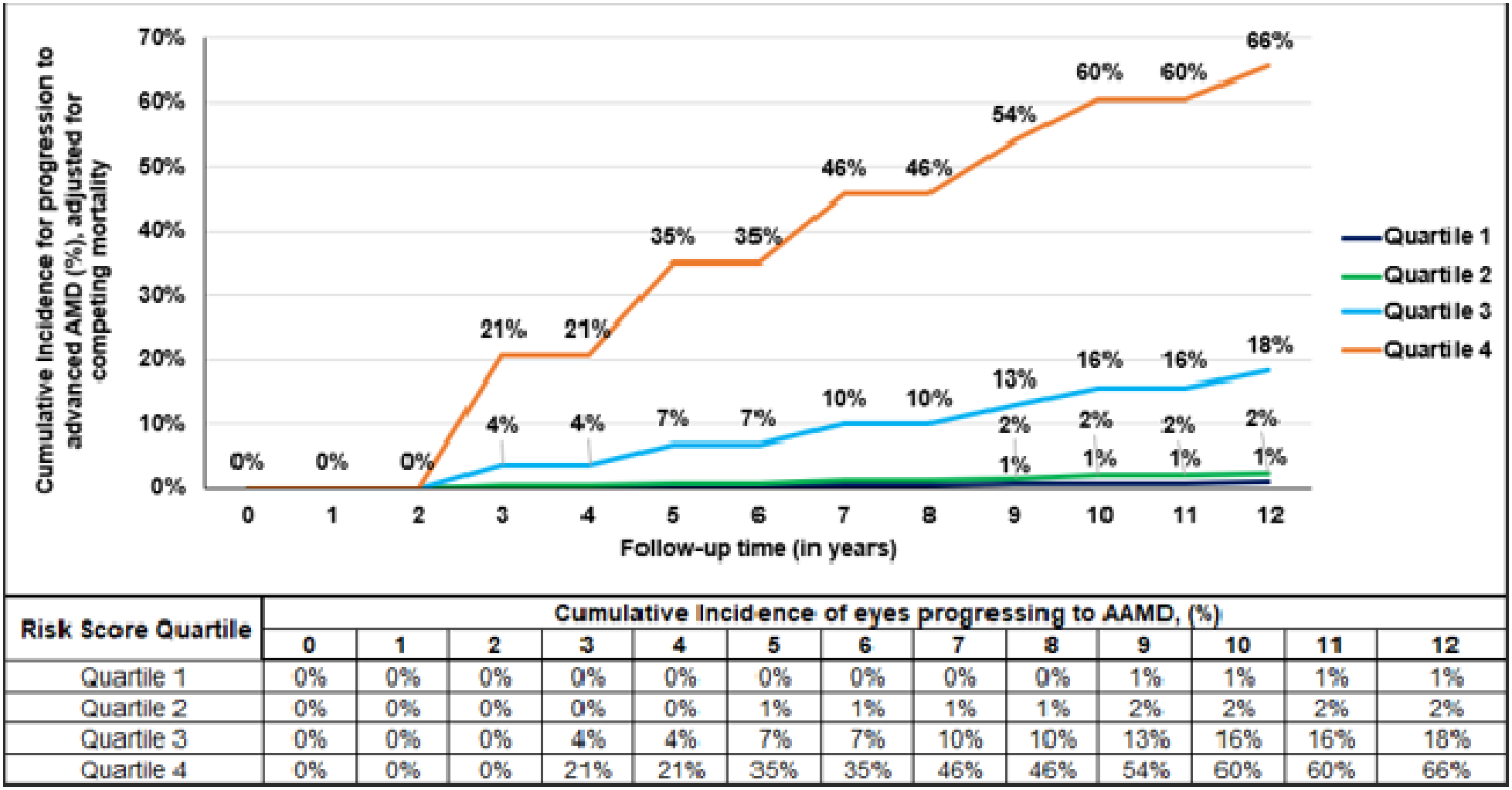
Kaplan-Meier curves by risk score quartiles, adjusted for competing mortality in the validation cohort.

### Role of baseline AMD severity as mediator

We conducted mediation analysis to assess whether baseline AMD stage mediates the association between risk factors in the risk score (demographic, lifestyle, ocular and genetic factors) and time to AAMD progression (**Figure 1** and **Table 4**). This analysis addresses a key mechanistic question: do risk factors act directly on progression, or do they operate primarily through their influence on baseline disease severity, or both?

**Table 4.** Mediation Analysis: Direct and Indirect effects of Risk score (X) on time to progression to Advanced AMD (T), Mediated through Baseline AMD Severity (M)

|  | **Pathway in Figure 1** | **Derivation Cohort (AREDS)**<br>**HR** | **Validation Cohort (SLCS)**<br>**HR** |
|---|---|---|---|
| **Direct effect of risk score, after controlling for baseline AMD severity (*d*)** | X → T \| M (*d*) | 2.7 | 2.2 |
| **Indirect effect of risk factors on progression through baseline AMD severity (*a×b)*** | X →M (*a*) and M → T (*b*) | 2.1 | 2.3 |
| **Total effect (a×b) + *d*** | - | 5.6 | 5.1 |
| **Percent of total effect on advanced AMD progression mediated by baseline AMD severity (%)** | - | 42% | 51% |

AMD = age-related macular degeneration; AREDS= Age-related eye disease study; HR = Hazard Ratio
SLCS= Seddon longitudinal cohort study
Risk score (X) computed using beta estimates from derivation cohort and includes age group, sex, education, race, body mass index, smoking status, baseline AMD status of fellow eye, family history of AMD, and genetic risk score. The risk score used in the prediction model includes baseline AMD severity, but the mediation analysis does not.

As seen in **Table 4**, the direct effect of risk factors on progression (adjusting for baseline severity) corresponded to a HR of 2.7 per unit increase in the risk score in AREDS. The indirect effect of risk factors on progression through their impact on baseline severity resulted in HR = 2.1. Together, these yielded a total effect of 5.6. The proportion of the total effect mediated by baseline AMD severity was 42%. In SLCS, the direct effect was HR of 2.2, the indirect effect was 2.3, and the total effect was 5.2, and the mediation proportion was 51%. Further details on regression estimates used in the mediation analysis are presented in **Supplemental Table 3**.

These results indicate that approximately half of the effect of baseline risk factors on progression operates through their influence on baseline disease severity, while the other half represents direct effects independent of baseline severity. This finding suggests that risk factors beyond baseline macular status influence progression both through their role in determining baseline disease severity and through independent mechanisms acting during the follow-up time.

### Online risk calculator implementation

Computational validation of the TypeScript-based ^41^ online calculator against the original SAS derivation model on the entire AREDS dataset (n=5908 eyes with missing/complete genetic data) confirmed 100% calculation concordance with maximum absolute differences of 0.00045, well within floating-point precision tolerance. This level of agreement confirms that the online implementation accurately replicates the statistical model.

The tool is designed to facilitate shared decision-making regarding personalized monitoring frequency and preventive strategies, including AREDS2-type supplementation, Mediterranean-style diet rich in lutein and zeaxanthin, smoking cessation, physical activity and weight management. ^42–52^ Information from such a score can also guide the frequency of imaging or streamline clinical trial enrollment based on individual risk of progression to advanced AMD.

The calculator is available online at https://siteman.wustl.edu/prevention/ydr/. **Figure 7** displays the landing page of the website and the results page for an example subject with intermediate AMD in one eye and AAMD in the fellow eye.

**Figure 7:**
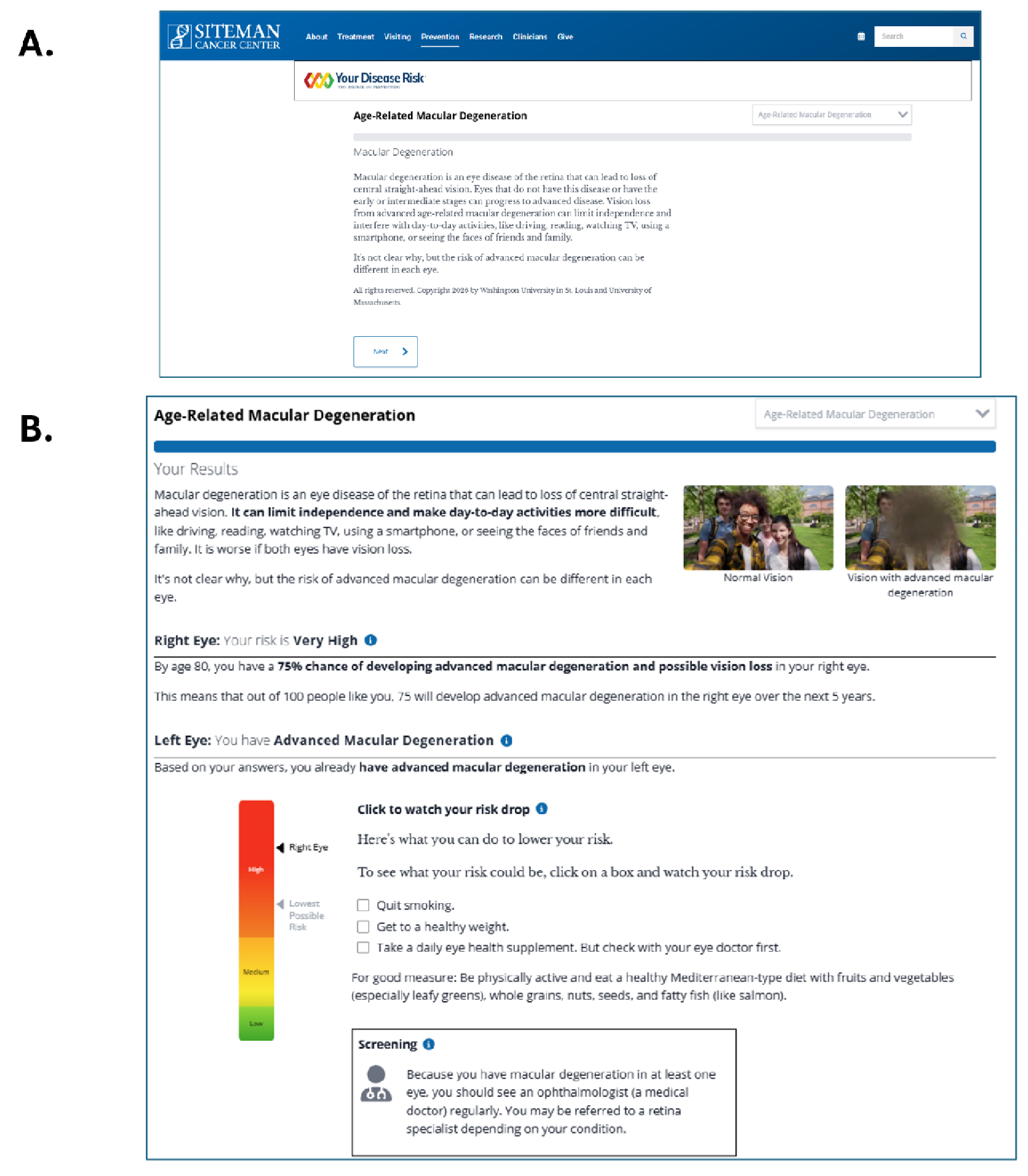
A. Landing page of the online calculator (https://siteman.wustl.edu/prevention/ydr/) for estimating 5 year eye-specific risk of progression to advanced age-related macular degeneration (AMD). The calculator incorporates demographic, lifestyle, ocular, family history, and genetic risk factors. B. Results page for a white female aged ≥75 years with body mass index = 26 and a current smoker. Her right eye has intermediate AMD, and the left eye is advanced. She reports no family history of AMD and her genetic risk score (GRSprogression) = 2.4 [known carrier for genetic variants such as *CFH* Y402H rs1061170, *ARMS2/HTRA1* rs10490924 and *C3* R102G (rs2230199)]. The risk of progression to advanced AMD for the right eye is 75% over the next 5 years. The 5-year risk estimate would drop to 56% if there is no genetic data input (not shown). The suggested modifiable point-of-care personalized recommendations include quitting smoking and weight management with increased intake of a Mediterranean style-diet rich in lutein-zeaxanthin and omega-3 fatty acids, along with recommended supplementation of AREDS2 multivitamins.

## DISCUSSION

### Principal findings and validation success

This study successfully validated an AREDS-derived risk prediction model for progression to advanced AMD in an independent cohort of comparable size with similar baseline predictors. The key finding is that the model derived from AREDS generalizes extremely well to SLCS: the AUC for 5 year and 12 year prediction of AMD progression over time was nearly identical between the derivation and validation cohorts (5 year AUC 0.86 / 0.87, respectively and 12 year AUC 0.90 in both). This consistency across two large, prospective cohorts with different enrollment strategies and geographic distributions provides strong evidence that the model’s predictive accuracy is robust and applicable to broader populations than the participants from the original derivation population alone.

Beyond demonstrating discrimination (the model’s ability to rank-order risk), we assessed calibration i.e. whether the predicted risks align with observed risks. The expected-to-observed ratio of 0.84 in SLCS indicates acceptable calibration, with the model’s predictions slightly underestimating risk.

In the validation cohort, the algorithm yielded a NPV of 99% over 5 years and 98% over 12 years where test-negative is defined as a risk score below the median (i.e. first two quartiles). Negative predictive value answers the question, ‘if I have a negative test, what is the probability that the disease will not progress?’. Therefore, the high NPV in our study is clinically important to accurately classify individuals who are not likely to progress and may need less frequent clinical follow-up.

Conversely in the test positive group (quartile 4 of the risk score), the PPV was 37% over 5 years and 58% over 12 years. This indicates a high likelihood of progression in the highest quartile of risk but also shows some variation in clinical outcome despite a high risk score, requiring the need for more frequent surveillance in this high risk population.

### Mediation by baseline disease severity

The mediation analysis revealed that approximately 42–51% of the total effect of risk score on progression to advanced AMD operates through the influence of baseline AMD disease severity, with the remaining half representing direct effects independent of baseline severity. This finding has important mechanistic implications and suggests at least two pathways by which risk factors influence progression: (1) through determining the baseline phenotype (individuals with high-risk genetic backgrounds, unhealthy lifestyles, or older age tend to have more advanced baseline disease), and (2) through direct effects on disease progression independent of baseline disease status.

The substantial indirect effect indicates the need to go beyond ordinary Cox regression analysis which may focus only on direct effects in assessing the overall lifelong effect of risk factors on progression. In particular, even if the direct effect is zero there still can be a substantial effect of risk factors on progression due to the indirect effect influencing the baseline AMD stage.

### Advances beyond previous AMD risk models

This study advances the field of AMD risk prediction in several methodological and substantive ways: 1) We identified baseline AMD severity as a critical mediator in the pathway from risk factors to progression. This mechanistic finding is novel and reveals that risk factors influence progression through two distinct pathways: one operating through baseline disease severity and another through independent mechanisms. These pathways may warrant different intervention strategies, though further investigation is needed. 2) The analysis accounted for correlated bilateral eye data, whereas some previous AMD risk models either used individuals rather than eyes as the unit of analysis and did not statistically adjust for dependence between eyes of the same individual. 3) The AMD status of the fellow eye was an independent predictor variable, recognizing that disease in one eye is strongly predictive of risk in the other, an important independent effect that has not been systematically incorporated into previous AMD risk models. 4) The genetic risk score used was based on 12 genetic variants significantly related to incidence of AMD progression rather than prevalence, improving on earlier models that included fewer variants or variants without established associations with progression since addition of genetic variants not associated with progression did not lead to improved risk classification and ended up adding random noise to the predictive model.^15,53^ 5) The original AREDS severity scale was converted to the CARMS grading system to enhance clinical applicability and generalizability. CARMS does not require detailed analysis of fundus photographs by a centralized Reading Center, making it more practical for routine clinical use. The high correlation between the AREDS and CARMS grading systems validates this conversion while improving clinical utility. 6) The model is implemented as a publicly accessible online risk calculator, removing the barrier posed by requiring complex genetic data or mathematical expertise for risk estimation. The calculator handles missing genetic data by using population allele frequencies, allowing risk estimation to proceed even when individual genetic data is unavailable, although the accuracy of prediction is compromised. This pragmatic approach expands access to personalized risk assessment for patients who have not undergone genetic testing or who have incomplete genomic data. It increases the need for obtaining genetic data for variants related to progression in the AMD population at a reasonable cost, to improve accuracy of risk prediction.

### Clinical applications and implications

The validated risk model has several important clinical applications. First, it can guide the frequency of personalized monitoring. Low-risk individuals (risk <10%) may safely be monitored less frequently (e.g., annually), reducing unnecessary office visits and frequent imaging while maintaining safety. Conversely, high-risk individuals should be monitored more frequently (e.g., every 3-6 months) with appropriate imaging modalities (OCT, OCT angiography) to detect early signs of progression.

Second, the model can facilitate shared decision-making regarding preventive interventions. Patients in the highest risk categories are candidates for intensive education regarding AREDS2-type supplementation, dietary modifications (Mediterranean-style diet rich in lutein and zeaxanthin, omega 3 fatty acids, control of calorie intake), smoking cessation programs, and management of cardiovascular risk factors (BMI, abdominal adiposity, etc.). Lifestyle interventions—weight reduction, exercise, and optimal nutrition—should also be emphasized across all risk groups. ^52^

Third, the model can streamline clinical trial enrollment by identifying high-risk populations most likely to experience disease progression within reasonable trial durations. Trials evaluating promising interventions (complement inhibitors, anti-inflammatory agents, neuroprotective compounds) could enroll participants at highest risk of progression, maximizing statistical power, minimizing sample sizes and reducing length of the study. ^6^

Fourth, the online calculator removes barriers to clinical implementation and supports population-level screening and stratification. With the expanding availability of direct-to-consumer genetic testing and increasing accessibility of genetic data through biobanks, implementation of a validated risk prediction model in public health settings or integrated healthcare systems may become feasible.

### Strengths

This study has several important strengths. Both cohorts were large, prospective, and well-characterized. SLCS participants underwent multimodal imaging (including OCT), which can enhance detection of early progression compared to color photography alone. The study employed rigorous statistical methods and adjustment for correlated eye data. External validation and replication in an independent cohort substantially strengthens confidence in real-world generalizability. The model includes both genetic and non-genetic factors, providing a more complete picture of progression risk than only genetic or only phenotypic models. Implementation of the model in a publicly accessible online calculator removes barriers to clinical adoption. Finally, mediation analysis provided insight into pathways by which the risk score influences progression through baseline disease stage.

### Limitations

Some limitations merit discussion. Both the derivation and validation cohorts are heavily represented by white participants and limited geographically to the United States, limiting generalizability to other racial/ethnic groups and other countries. Future validation in diverse populations is needed to assess whether risk factor associations and model performance are consistent across populations.

The genetic component of the model depends on accurate genotyping and may be less precise in individuals with admixed ancestry or rare genetic variants not captured by array-based genotyping. For individuals with incomplete genetic data, the calculator uses population allele frequencies, which may result in less precise risk estimates. Additionally, the model was developed in a specific healthcare and surveillance context (intensive ophthalmologic monitoring and standardized imaging); its predictive performance in routine clinical settings with variable monitoring intensity is unknown.

Finally, while the model has excellent discrimination (ability to rank-order risk), the absolute risks are estimates and individual predictions carry inherent uncertainty. Shared decision-making should emphasize that predicted risks are population-level estimates as seen with risk prediction models for other diseases, and may not apply perfectly to individual patients, particularly those with unusual combinations of risk factors or comorbidities.

## CONCLUSIONS

This study provides evidence that the AREDS-derived risk prediction model for progression to advanced AMD is robust and generalizable to an independent validation cohort. The model demonstrates excellent discrimination and acceptable calibration, with nearly identical performance across derivation and validation cohorts. Integration of non-genetic factors (demographics, lifestyle), ocular variables (fellow eye status, baseline severity), and genetic factors provide substantially better prediction than any single factor alone. A high negative predictive value in the test-negative group is important clinically to identify low-risk eyes that may require less frequent clinical evaluations. The mediation analysis indicates that approximately half of the effect of risk factors operates through their influence on baseline disease severity, while half represents direct effects on progression independent of baseline stage of AMD.

Implementation of the model as a publicly accessible online calculator removes barriers to clinical translation and enables personalized risk assessment and shared decision-making in routine ophthalmologic practice. Future studies should assess model performance in diverse racial/ethnic populations, in routine clinical settings, and in association with intervention trials testing the efficacy of risk-stratified treatment strategies. With continually expanding healthcare-associated biobanks and direct-to-consumer genetic testing, population-level implementation of evidence-based risk prediction including genetic information is increasingly feasible and may optimize AMD management and reduce preventable vision loss.

## Data Availability

All data produced in the present study are available upon reasonable request to the authors or publicly available at NIH Database of Genotype and Phenotypes through accession number phs000001.v3.p1

## ACKNOWLEDGEMENTS

Grant Support: Supported in part by NIH R01-EY011309, R01-EY028602, R01-EY022445 Bethesda, MD; American Macular Degeneration Foundation, Northampton, MA; Macular Degeneration Center of Excellence, University of Massachusetts Chan Medical School, Department of Ophthalmology and Visual Sciences, Worcester, MA. The sponsor or funding organization had no role in the design or conduct of this research.

The authors would like to thank the team at Your Disease Risk for their collaboration in developing the implementation tool including but not limited to Graham A. Colditz and Hank Dart; team at Integrity Web Developer for their expertise in web development and maintenance of the website; and Marion McPhee (Channing Lab) for assistance in statistical programming.

Commercial Relationships: Johanna Seddon (No Financial Disclosures); Dikha De (No Financial Disclosures); Bernard Rosner (No Financial Disclosures). All Authors attest meeting ICJME criteria for authorship.

---

**Supplemental Table 1.** Cross Tabulation of AMD Severity using AREDS Severity Scale by CARMS Stage in the AREDS dataset at Baseline

| **AREDS SEVERITY SCALE** | **CLINICAL AGE-RELATED MACULOPATHY STAGING** |  |  |  |  |  |
|  | **1** | **2** | **3** | **4** | **5** | **Total** |
|---|---|---|---|---|---|---|
| **1** | 2146 (98%) | 293 (21%) | 0 (0%) | 0 (0%) | 0 (0%) | **2439** |
| **2** | 41 (2%) | 635 (75%) | 85 (28%) | 0 (0%) | 0 (0%) | **761** |
| **3** | 0 | 173 | 138 | 0 | 0 | **311** |
| **4** | 0 | 238 | 350 | 0 | 0 | **588** |
| **5** | 0 (0%) | 30 (4%) | 343 (71%) | 0 (0%) | 0 (0%) | **373** |
| **6** | 0 | 0 | 464 | 0 | 0 | **464** |
| **7** | 0 | 0 | 493 | 0 | 0 | **493** |
| **8** | 0 | 18 | 171 | 0 | 0 | **189** |
| **9** | 0 (0%) | 0 (0%) | 8 (0.4%) | 36 (98%) | 0 (0%) | **44** |
| **10** | 0 | 0 | 0 | 21 | 0 | **21** |
| **11** | 0 (0%) | 0 (0%) | 9 (0.6%) | 0 (2%) | 202 (100%) | **211** |
| **12** | 0 | 0 | 0 | 1 | 4 | **5** |
| **Total** | **2187** | **1387** | **2061** | **58** | **206** | **5899** |

AMD = age-related macular degeneration; AREDS = Age-related Eye Disease Study; CARMS = Clinical age-related maculopathy staging system
All percentages are column percentages.
Spearman-rank correlation coefficient (ρ=0.90)

**Supplemental Table 2.** Baseline Ocular Charateristics of Eyes by Progression to Advanced Age-Related Macular Degeneration in Derivation and Validation cohorts over 12 years of Follow-up.

| **Variables** | **Derivation Cohort (AREDS)** |  |  | **Validation Cohort (SLCS)** |  |  |
|  | **Non-progressing eyes<br>(N,%)<br>N = 4090 (81)** | **Eyes progressing to AAMD<br>N (%)<br>N = 937 (19)** | **HR (95% CI)<sup>a</sup>;<br>P-Value** | **Non-progressing eyes<br>(N,%)<br>N = 4090 (81)** | **Eyes progressing to AAMD<br>N (%)<br>N = 1246 (21)** | **HR (95% CI)<sup>a</sup>;<br>P-Value** |
|---|---|---|---|---|---|---|
| **Fellow Eye Satus at Baseline** |  |  |  |  |  |  |
| Non-advanced | 3916 (96) | 690 (74) | *1.0 (Ref)* | 4474 (96) | 932 (75) | *1.0 (Ref)* |
| Advanced | 174 (4) | 247 (26) | 2.5 (2.1 - 2.9); <0.001 | 188 (4) | 314 (25) | 2.2 (1.8 - 2.6); <0.001 |
| **Baseline AMD severity** |  |  |  |  |  |  |
| 1: No AMD | 1928 (47) | 16 (2) | *1.0 (Ref)* | 2768 (59) | 54 (4) | *1.0 (Ref)* |
| 2: Early AMD | 1133 (28) | 95 (10) | 8.0 (4.6 - 13.9); <0.001 | 1086 (23) | 263 (21) | 9.0 (6.4 - 12.7); <0.001 |
| 3: Intermediate AMD | 1029 (25) | 826 (88) | 40.5 (23.8 - 68.7); <0.001 | 808 (17) | 929 (75) | 26.0 (18.6- 36.4); <0.001 |

AAMD = advanced age-related macular degeneration; AREDS = Age-related Eye Disease Study; CI = Confidence Interval; HR = Hazard Ratio; SLCS = Seddon Longitudinal Cohort Study
<sup>a</sup> Model adjusted for age group, race, sex, education, body mass index, smoking status, family history of AMD and 12 genetic variants in the cohorts seperately.

**Supplemental Table 3.** Cox Proportional Hazards and Multinomial Logistic Regression estimates contributing to the Mediation Analysis in the association between the Risk Score (X) ^a^ and time to progression to Advanced AMD (T), mediated by Baseline AMD severity (M) over 12-years of follow-up.

| **Mediation pathway in Figure 1** | **Regression Model** | **Parameter / contrast** | **Derivation cohort (AREDS)** | **Validation cohort (SLCS)** |
|---|---|---|---|---|
| **a path:** Risk score (X) → baseline AMD severity (M) | Generalized-logit logistic | Severity 2 vs 1, OR (95% CI) per 1-unit increase in risk score *(See Equation S.3 in Supplemental Appendix)* | 1.45 (1.30–1.61) | 2.11 (1.90–2.34) |
|  |  | Severity 3 vs 1, OR (95% CI) per 1-unit increase in risk score *(See Equation S.3 in Supplemental Appendix)* | 3.61 (3.24–4.01) | 4.42 (3.97–4.92) |
| **b path:** Baseline AMD severity (M) → time to AAMD progression (T) | Cox proportional hazards | Severity 2 vs 1, HR (95% CI) | 7.96 (4.56–13.88) | 9.23 (6.55–13.01) |
|  |  | Severity 3 vs 1, HR (95% CI) | 40.47 (23.84–68.71) | 26.75 (19.13–37.40) |
| **a×b:** Indirect effect of risk score through baseline AMD severity | Derived from generalized-logit and Cox regression coefficients | HR (*See Equation S.4 in Supplemental Appendix* ) | 2.06 | 2.31 |
| **d path:** Direct effect, risk score (X) → AAMD progression (T), adjusted for baseline AMD severity (M) | Cox proportional hazards, adjusted for baseline AMD severity | HR (95% CI) per 1-unit increase in risk score | 2.72 (2.48–2.99) | 2.23 (2.02–2.46) |
| **Total effect: (a×b) + d** | Derived<sup>b</sup> | HR<sup>b</sup> | 5.61 | 5.14 |
| **Proportion mediated:**<br>$\frac{a \times b}{[(a \times b) + d]} \times 100\%$ | Derived<sup>c</sup> | % mediated by baseline AMD severity (*See Equation S.5 in Supplemental Appendix* )<sup>c</sup> | 42 | 51 |

AAMD = advanced age-related macular degeneration; AREDS = Age-Related Eye Disease Study; CI = Confidence Interval; HR = Hazard Ratio; SLCS = Seddon Longitudinal Cohort Study;
<sup>a</sup> Risk score (X) computed using beta estimates from derivation cohort and includes age group, sex, education, race, body mass index, smoking status, baseline AMD status of fellow eye, family history of AMD, and genetic risk score. The risk score used in the prediction model includes baseline AMD severity, but the mediation analysis does not.
<sup>b</sup> On the log-hazard scale, the total effect is the sum of direct and indirect effects; on the HR scale, HR<sub>total</sub>=HR<sub>direct</sub>×HR<sub>indirect</sub>
<sup>c</sup> The proportion mediated was calculated as log(HR<sub>indirect</sub>)/log(HR<sub>total</sub>)×100.

## SUPPLEMENTAL APPENDIX

### I. Risk Score = 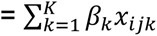

where *β_k_* is the regression coefficient for the *k*^th^ variable and *x_ijk_* is the value of the *k^t^*^h^ variable for the *j^t^*^h^ eye of the *i*^th^ subject, k = 1, ….. K.

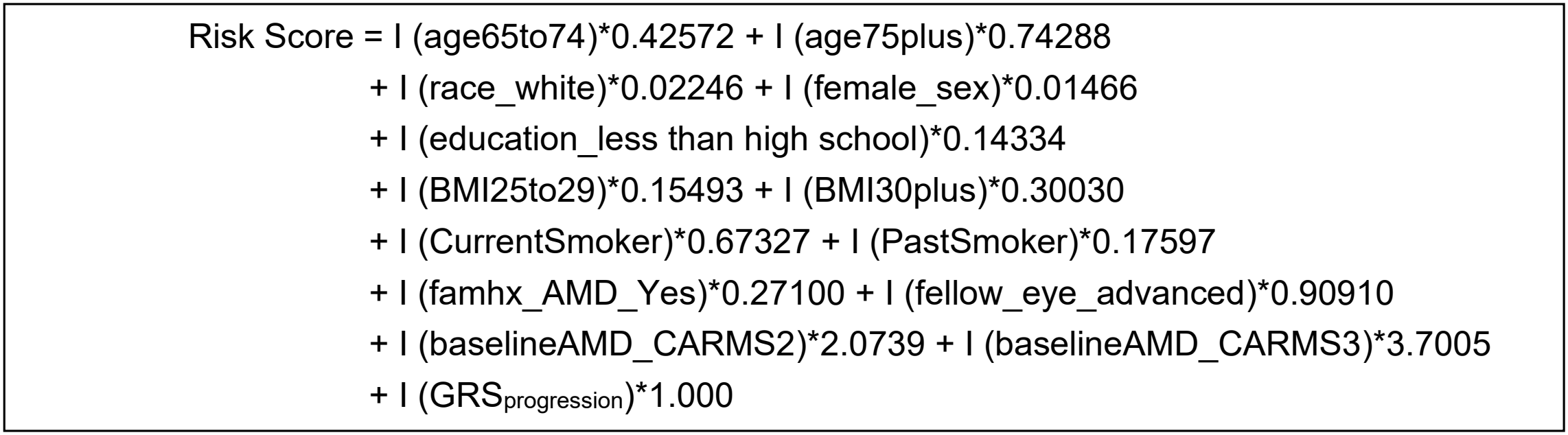

where I (a) = 1 if true; = 0 if otherwise.

where the **Genetic Risk Score for progression (GRS_progression_)** = 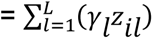

where *γ_l_* is the regression coefficient for the *l*^th^ genetic variant and *z_il_* is the number of risk alleles for the *l^th^* variant of the *i^th^* subject, *l* = 1,…..L

For each variant, the value of the beta estimate indicates the risk per risk allele for a specific variant (the risk allele is in parenthesis).

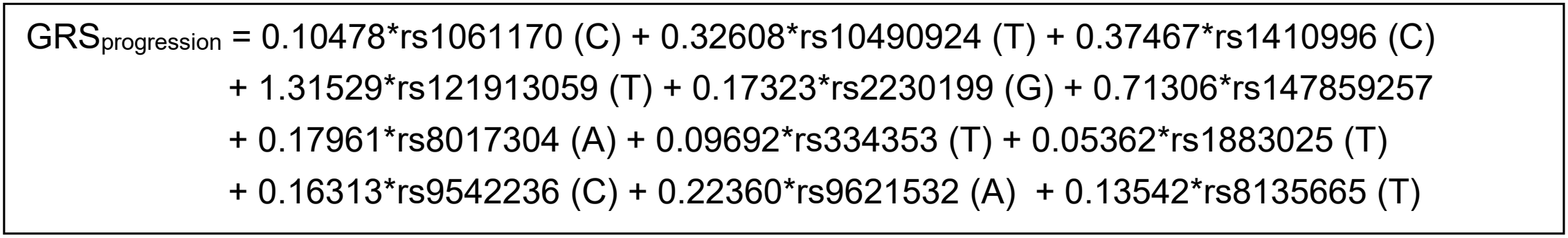

|  |
|---|
| GRS<sub>progression</sub> = 0.10478*rs1061170 (C) + 0.32608*rs10490924 (T) + 0.37467*rs1410996 (C)<br>+ 1.31529*rs121913059 (T) + 0.17323*rs2230199 (G) + 0.71306*rs147859257<br>+ 0.17961*rs8017304 (A) + 0.09692*rs334353 (T) + 0.05362*rs1883025 (T)<br>+ 0.16313*rs9542236 (C) + 0.22360*rs9621532 (A) + 0.13542*rs8135665 (T) |

CARMS = Clinical age-related maculopathy staging system ^1^

### II. MEDIATION ANALYSIS

The original proportional hazards (PH) model is given by:

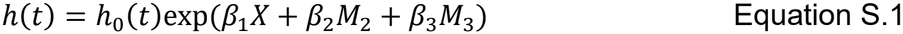

where X = risk score without including the beta estimates for baseline AMD severity,

*M*_2_ = 1 if an eye is in AMD severity stage 2 (i.e., early AMD) at baseline, = 0 otherwise, *M*_3_ = 1 if an eye is in AMD severity stage 3 (i.e., intermediate AMD) at baseline, = 0 otherwise.

Note that *β*_1_ (i.e. regression coefficient or the log-hazard ratio for X) is obtained from a PH model that also includes *M*_2_ and *M*_3_.

The primary exposure was the risk score (X) which was mean centered prior to analysis such that the estimated coefficients can be approximated better later in the analysis. This risk score was calculated from the beta estimates obtained from the risk score, excluding M (Equation S.1). Baseline AMD severity was modeled as a categorical mediator with three levels, using severity 1 as the reference category.

The direct effect (D) is the effect of the risk score on incident AAMD beyond its association with baseline AMD status. The direct effect (log hazard ratio) of a 1 unit increase in X = *β*_1_ = *D*.

The indirect effect (I) is the effect of the risk score on incident AAMD that is explained by its association with baseline AMD status. To estimate the indirect effect, we must look at the association between the mediator, M = (*M*_2_, *M*_3_) and X. Since the mediator has 3 categories, we use a multinomial logistic regression model given by Equation S.2:

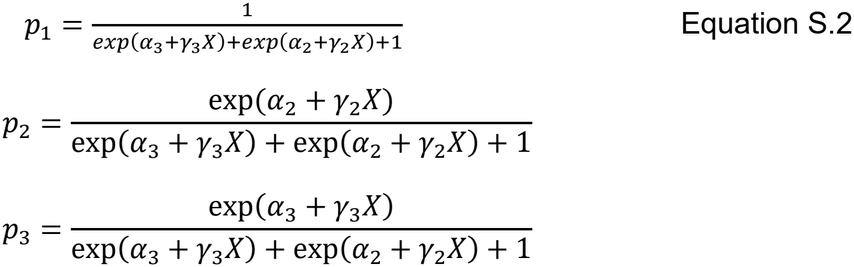

where *p*_2_ = Pr(*M*_2_ = 1), and *p*_3_ = Pr(*M*_3_ = 1). Note that *γ*_2_ = log odds ratio of being in AMD severity stage 2 vs. stage 1 for a 1-unit increase in X, and *γ*_3_ = log odds ratio of being in AMD severity stage 3 vs. stage 1 for a 1-unit increase in X.

The issue is that a 1-unit increase in X does not result in a linear increase in *p*_2_ or *p*_3_. However, if we mean-center the risk score X and use a 1^st^ order Taylor series approximation for *p*_2_ as a function of X, we obtain:

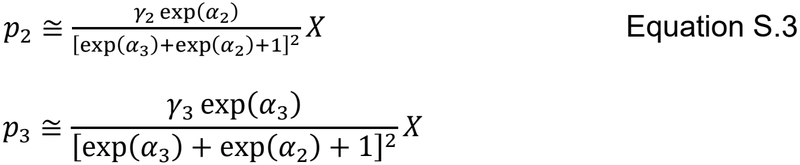

Therefore, combining Equations S.1 and S.3, the indirect effect of a 1-unit increase of X on the probabilities of *M*_2_ = 1, and *M*_3_ = 1 approximately equals:

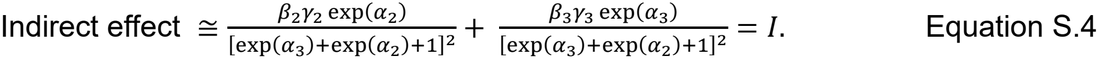

The total effect = *I + D*, and the % of the effect of a 1-unit increase in X that is mediated by *M*_2_ and *M*_3_ is given by:

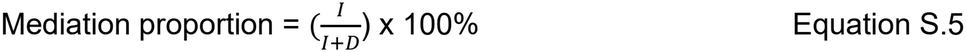

Therefore, the mediation proportion is defined as the proportion of the total effect of the risk score that is explained through mediation by baseline AMD status.

